# Repeated Superselective Intraarterial Bevacizumab Following Blood Brain Barrier Disruption for Recurrent Unifocal High-Grade Glioma: A Phase I/II Trial

**DOI:** 10.64898/2026.12.17.26370463

**Authors:** Seth M Mejia, Evan Keister, Tamika Wong, Sanskruti (Sana) Bokil, Faith Singh, Juan Alzate, Sara Massimo, Olivia Volk, Simon A. Menaker, Yafell Serulle, David Langer, John Boockvar

## Abstract

**Background:** Recurrent high-grade glioma (rHGG) remains difficult to treat because of limited drug delivery and persistent tumor-supporting vascular niches. We investigated the safety and potential efficacy of repeated superselective intra-arterial cerebral infusions (SIACI) of bevacizumab (BV) following blood-brain barrier disruption (BBBD) in patients with rHGG.

**Methods:** The first SIACI BV treatment was designated day 0, with subsequent treatments administered after radiographic progression. Tumor response was assessed radiographically, and progression-free survival (PFS) and overall survival (OS) were estimated using Kaplan-Meier methods.

**Results:** In the cohort of 35 patients, the median PFS was 2.3 months (95% CI, 2.0–3.0), with estimated 1-, 2-, 3-, 4-, 5-, and 6-month PFS rates of 91.4% (95% CI, 75.7–97.2), 68.6% (50.5–81.2), 34.3% (19.3–49.8), 14.3% (5.2–27.7), 11.4% (3.6–24.2), and 8.6% (2.2–20.6), respectively. Median OS was 9.7 months (95% CI, 8.0–11.5), with estimated 6-, 12-, 18-, and 24-month OS rates of 88.3% (95% CI, 71.8–95.4), 32.4% (17.6–48.1), 11.8% (3.7–24.9), and 5.9% (1.1–17.2), respectively. In total, 66 Grade 1, 41 Grade 2, 20 Grade 3, and 2 Grade 4 adverse events were reported. Of these, 9 Grade 1, 2 Grade 2, 8 Grade 3, and 1 Grade 4 events were considered possibly or probably related to the study treatment or procedure.

**Conclusions:** Repeated SIACI BV following BBBD was feasible and generally well tolerated in patients with rHGG. Survival outcomes were comparable to those reported with existing BV-based approaches, supporting further prospective controlled evaluation of repeated SIACI BV delivery.

**Key Points:**

- Repeated IA BV after BBBD was feasible and generally well tolerated in rHGG.
- Median PFS and OS were 2.3 and 9.7 months, respectively, in the repeated-dose cohort.
- Post-treatment disease control was brief, warranting further study of dosing schedules.

**Importance of the Study:** Recurrent high-grade glioma remains difficult to treat, in part because heterogeneous blood-brain barrier permeability limits effective drug delivery. This prospective phase I/II study evaluates repeated superselective intraarterial bevacizumab following osmotic blood-brain barrier disruption in patients with recurrent unifocal high-grade glioma. Repeated treatment was feasible and generally well tolerated, with median progression-free and overall survival of 2.3 and 9.7 months, respectively, in the repeated-dose cohort. Because retreatment was administered only after radiographic progression, progression-free survival primarily reflected disease control following the initial infusion, while post-retreatment intervals were relatively short. These findings extend prior single-dose experience by demonstrating the feasibility of repeated regional bevacizumab delivery and support further study of standardized retreatment schedules and controlled comparisons with systemic bevacizumab-based approaches.

## Introduction

Glioblastoma (GBM) is the most common and aggressive primary malignant brain tumor in adults and remains associated with poor survival despite maximal safe resection followed by radiotherapy with concurrent and adjuvant temozolomide, with a median overall survival (OS) of approximately 14-17 months in clinical trials and shorter in population-based registries.^1, 2^ Nearly all patients ultimately develop recurrent disease, for which treatment options remain limited and no single strategy has been established as a standard of care; current guidelines emphasize clinical trial enrollment whenever possible.^3, 4^

Bevacizumab (BV), a humanized monoclonal antibody targeting vascular endothelial growth factor (VEGF), has demonstrated radiographic activity in recurrent GBM (rGBM) and is approved for this indication in the United States.^5^ In the phase II BRAIN study, intravenous (IV) BV monotherapy achieved an objective response rate of 28.2%, 6-month progression-free survival (PFS) of 42.6%, and median OS of 9.2 months.^5^ However, subsequent trials, including EORTC 26101 in rGBM and AVAglio and RTOG 0825 in newly diagnosed GBM, demonstrated improvements in PFS without corresponding OS benefits.^6–8^ IV BV therefore offers meaningful disease control and symptom palliation in rGBM, but its impact on OS remains limited.

Beyond its uncertain survival benefit, systemic BV presents several clinical and therapeutic limitations. It requires repeated administration, commonly every 2 weeks, and is associated with clinically relevant adverse events (AEs) including hypertension, arterial and venous thromboembolism, hemorrhage, and impaired wound healing.^9^ Moreover, drug delivery to gliomas remains heterogeneous, as regional blood-brain barrier (BBB) disruption permits variable drug penetration across the tumor core and infiltrative margins, limiting exposure of tumor-supporting vascular niches.^10^ At approximately 149 kDa, BV has limited permeability across the intact BBB, which generally restricts passive diffusion to molecules smaller than 400– 600 Da.^11, 12^ Although disruption of the blood-tumor barrier may permit some antibody penetration, regions with relatively preserved BBB integrity remain difficult to access.^12, 13^ These considerations provide a rationale for alternative delivery strategies to address BBB-related barriers to drug penetration, increase regional drug exposure, and potentially reduce the systemic toxicity associated with frequent IV dosing.

Superselective intra-arterial cerebral infusion (SIACI) delivers drug directly into the arterial territory supplying the tumor, potentially increasing local concentration and drug activity relative to systemic administration.^14^ Combining SIACI with osmotic BBB disruption (BBBD) using mannitol may further enhance drug delivery into regions of otherwise limited vascular permeability.^15, 16^ Earlier work established the feasibility of a single SIACI BV infusion following BBBD in recurrent malignant gliomas, with radiographic reductions in tumor enhancement, volume, and perfusion and no dose-limiting toxicity at doses up to 15 mg/kg.^17^ Despite these preliminary findings, the safety and feasibility of repeated SIACI BV delivery across successive episodes of progression have not been prospectively evaluated in recurrent high-grade gliomas (rHGG).

We present results from a prospective, non-randomized phase I/II trial conducted across two tertiary care centers to assess repeated SIACI BV after BBBD in patients with unifocal rHGG (NCT01269853). We hypothesized that repeated high-dose SIACI BV at 15 mg/kg following BBBD would be safe and feasible and would demonstrate favorable PFS and OS in rHGG patients.

## Methods

### Patient Eligibility

This trial is a non-randomized, open label, two-arm prospective study, for patients with relapsed or refractory GBM, anaplastic astrocytoma (AA), or anaplastic mixed oligoastrocytoma (AOA). Arm 1 included patients with multifocal and/or leptomeningeal disease, while Arm 2 included patients with unifocal tumors. This clinical trial was approved by the U.S. Food and Drug Administration (Investigation New Drug 107,402), Weill Cornell Medical College Institutional Review Board (IRB), and the Northwell Health IRB. Patients in Arm 2 were enrolled between February 2011 and May 2025. Inclusion criteria for this trial included: age 18 years or older; histologically confirmed relapsed or refractory GBM, AA, or AOA; at least one confirmed and evaluable biopsy-proven tumor site; and a Karnofsky Performance Status (KPS) of at least 70. Exclusion criteria included prior treatment with more than two cycles of IV BV; pregnancy or lactation; and significant intercurrent medical conditions that would interfere with the patient’s ability to comply with study procedures. Patients were enrolled if they met all eligibility criteria and provided written informed consent. For the present analysis, we only included patients enrolled in Arm 2, which reached the target enrollment of 35 patients who received at least 2 doses of treatment. Patients enrolled in Arm 1 were excluded from this analysis because that arm remains open to enrollment. This trial was designed to evaluate the safety and efficacy of repeated IA BV administration; accordingly, patients who received only a single dose of IA BV were analyzed separately from the overall repeated-dose cohort analysis.

### Treatment Plan

At the baseline visit, all patients underwent physical and neurological examinations, laboratory testing, and contrast-enhanced MRI. Day 0 was defined as the date of the first dose of IA BV administration. All procedures were performed under fluoroscopic guidance in a neuroangiography suite. Following common femoral artery access, cerebral angiography identified the optimal arterial territories for drug delivery. A microcatheter was navigated into the tumor-supplying arterial distribution, with final positioning confirmed by superselective angiography. Hyperosmotic BBBD was performed using IA 20% mannitol (12.5 mL over 120 seconds), followed by BV infusion (15 mg/kg over 10 minutes). For lesions supplied by multiple arterial territories, up to two selective or superselective infusion sites were used, with the total BV dose divided according to vascular supply and mannitol administered at each site before BV. Control angiography was performed afterward to assess vessel patency and exclude vascular complications.

Following initial treatment, to assess for adverse events (AEs) and radiographically confirmed progression of disease (POD), patients were evaluated monthly with physical and neurological examinations, laboratory testing, and contrast-enhanced MRI. Upon POD, patients received a second IA BV infusion using the same treatment protocol. Patients could receive up to three IA BV infusions in total (Figure 1). Concomitant medications and AEs were recorded throughout study participation.

**Figure 1.**
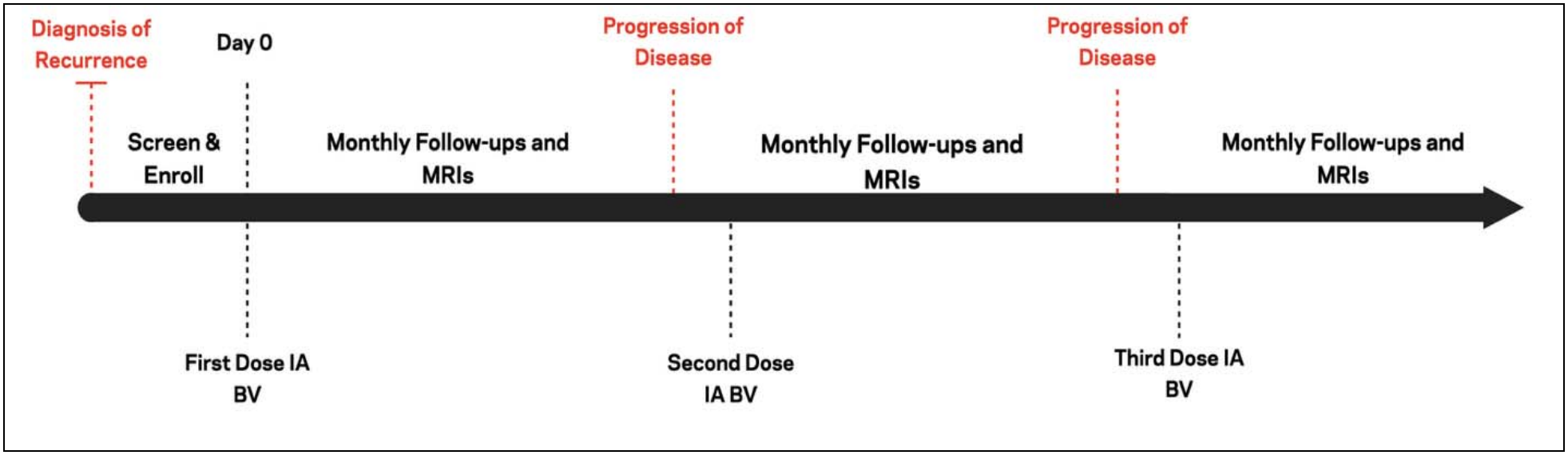
Treatment timeline for repeated IA BV administration. Following diagnosis of recurrent disease, patients received the first IA BV infusion on day 0. Subsequent IA BV infusions were administered upon radiographically confirmed disease progression, for a maximum of three total infusions. Spacing between radiographic progression and subsequent IA BV infusion is schematic and does not represent a standardized treatment interval. Created in BioRender. Mejia, S. (2026) https://BioRender.com/qr85tq7 Alt text: Horizontal timeline illustrating the repeated intraarterial bevacizumab treatment protocol. The first infusion occurs on day 0 following screening and enrollment, with monthly follow-up assessments and MRIs. Second and third infusions occur after radiographically confirmed disease progression.

### Evaluation of Response

The primary endpoint for this trial was OS, defined as the time from first IA administration of BV to date of death from any cause. The secondary endpoint was PFS, defined as the time from first IA administration of BV to radiographically confirmed POD, which was assessed by a neuroradiologist using the Response Assessment in Neuro-Oncology (RANO) criteria.^18^

### Adverse Event Monitoring

Clinical and radiographic assessments were conducted at frequent intervals to monitor for early treatment-related toxicities following IA BV administration. AEs were graded according to Common Terminology Criteria for AEs (CTCAE) v5.0 criteria and were generally consistent with those reported in prior studies.^17, 19^

### Statistical Analysis

The Kaplan-Meier product-limit method was used to estimate median PFS and OS, with corresponding 95% confidence intervals (CIs), as well as PFS and OS probabilities at prespecified time points. PFS probabilities were estimated at 1, 2, 3, 4, 5, and 6 months, and OS probabilities at 6, 12, 18, and 24 months. Survival analyses were performed for the overall repeated-dose cohort, separately for patients with confirmed GBM WHO Grade 4 IDH-WT, and for patients receiving only a single-dose.

Exploratory univariate Cox proportional hazards regression analyses were performed to evaluate associations of patient and tumor characteristics with PFS and OS, with sample sizes varying according to covariate data availability. Multivariable models included three a priori covariates selected for clinical relevance and data completeness, applied consistently across the overall repeated-dose cohort and confirmed IDH1-WT GBM subgroup. Model complexity was restricted to reduce overfitting, yielding approximately 9–12 events per variable, consistent with the traditional 10-events-per-variable heuristic.^20, 21^ Hazard ratios (HRs), 95% CIs, and *p*-values were reported. Given the limited sample size, all analyses were considered exploratory.

Statistical significance was defined as a two-sided *p*-value of less than 0.05. Kaplan-Meier survival estimates were performed using Python version 3.12, using pandas and NumPy for data management and lifelines for survival analyses. Univariate and multivariate Cox Proportional Hazards analyses were performed using IBM SPSS Statistics, version 29.0.2.0. Kaplan-Meier curves were visualized using GraphPad Prism version 10.6.1.

## Results

### Patient demographics

Between February 2011 and May 2025, 52 patients were enrolled, of whom 35 received at least two IA BV infusions and comprised the overall repeated-dose cohort. The remaining 17 patients received a single infusion, and their outcomes are reported separately (Figure 2).

**Figure 2.**
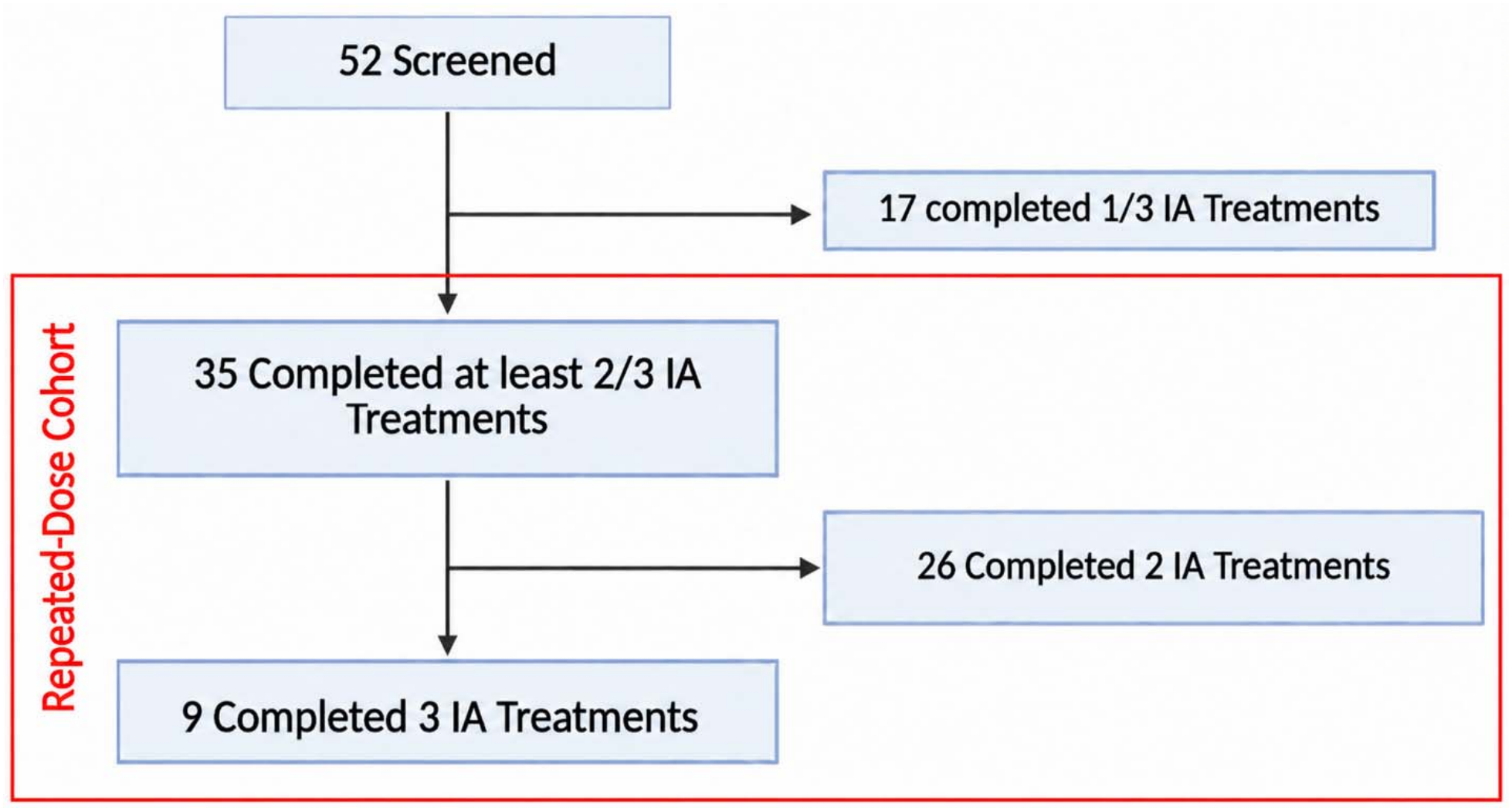
Study inclusion and evaluability. A total of 52 patients were screened and enrolled. Of these, 35 patients received at least two IA treatments and were included in the repeated-dose cohort; 26 patients received two IA treatments and nine completed all three IA treatments. The remaining 17 patients received one infusion, and their survival outcomes were analyzed separately. Created in BioRender. Mejia, S. (2026) https://BioRender.com/grg3qms Alt text: Flowchart showing 52 enrolled patients, of whom 35 received at least two intraarterial bevacizumab treatments and 17 received only one. Among the 35 patients in the repeated-dose cohort, 26 received two treatments and nine received three treatments.

Baseline characteristics are summarized in Table 1. The repeated-dose cohort (n=35) had a median age of 55 years, (IQR: 44-63; Range: 18-74) with confirmed IDH1-WT GBM in 28 patients. MGMT promoter methylation status was available in 25 patients, including 16 with unmethylated and 9 with methylated tumors. Tumors were most commonly multiregional, defined as unifocal lesions extending across multiple surface (non-deep) lobes (n=11, 31.4%), followed by frontal (n=8, 22.9%), parietal (n=7, 20.0%), temporal (n=5, 14.3%), deep-seated (n=3, 8.6%), and occipital (n=1, 2.9%) locations. Deep-seated tumors involved the thalamus alone (n=2) or both the thalamus and basal ganglia (n=1). The median tumor volume was 14.0 cm³ (range, 0.82–47.0; n=26). Among the confirmed GBM subgroup (n=28), median age was 55 years, MGMT status was available in 22 patients, and median tumor volume was 16.0 cm³ (n=23).

**Table 1.**
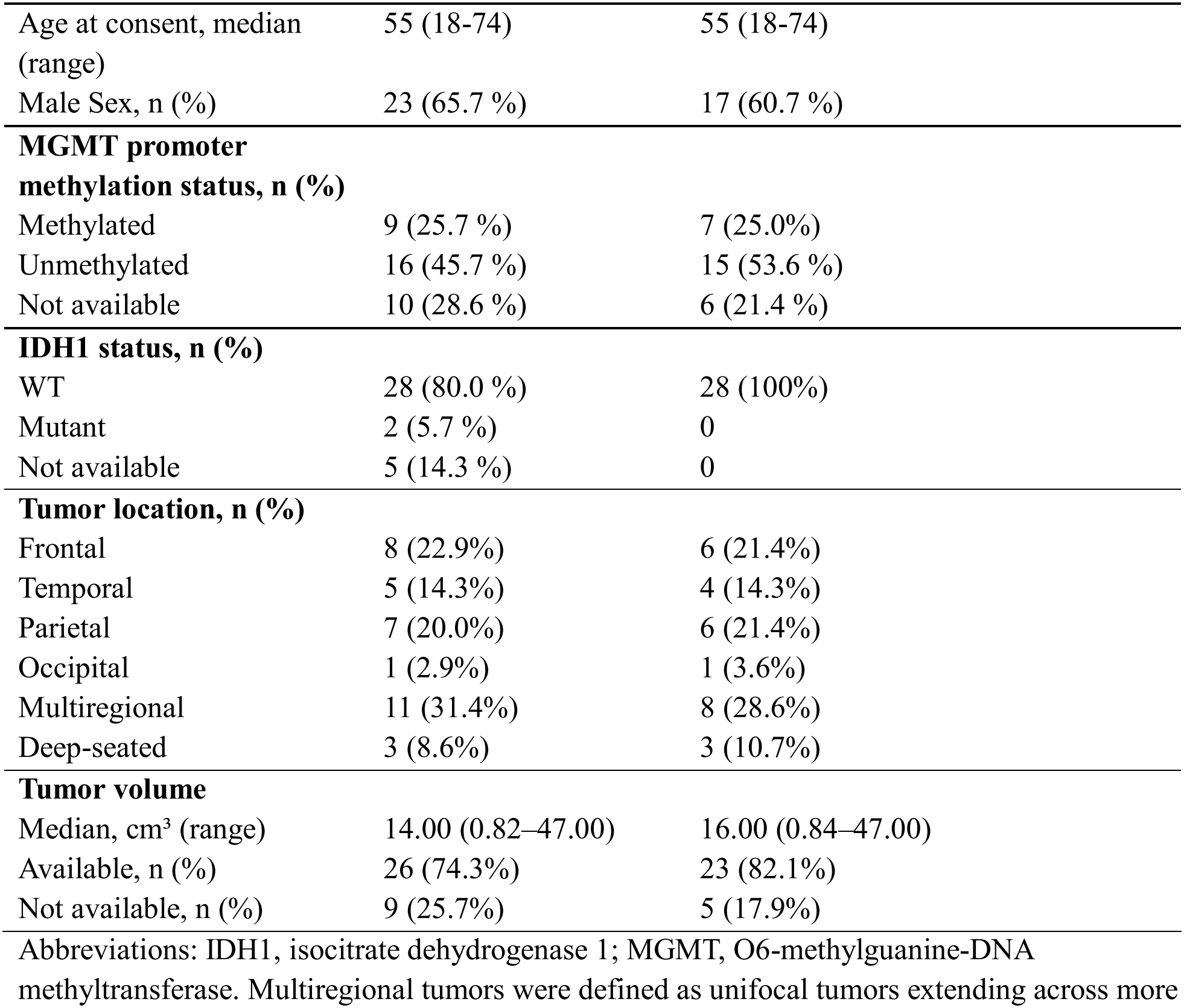
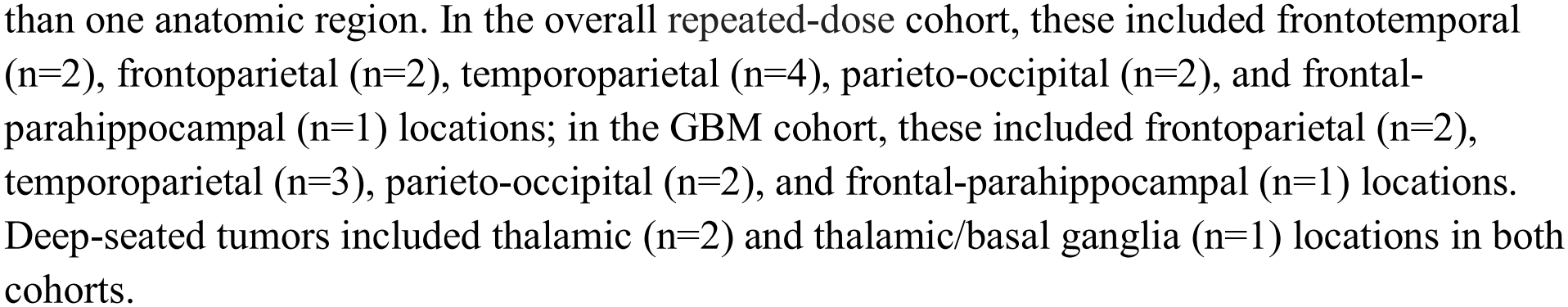
Baseline demographic and molecular characteristics of the repeated-dose cohort.

|  |  |  |
|---|---|---|
| Age at consent, median (range) | 55 (18-74) | 55 (18-74) |
| Male Sex, n (%) | 23 (65.7 %) | 17 (60.7 %) |
| **MGMT promoter methylation status, n (%)** |  |  |
| Methylated | 9 (25.7 %) | 7 (25.0%) |
| Unmethylated | 16 (45.7 %) | 15 (53.6 %) |
| Not available | 10 (28.6 %) | 6 (21.4 %) |
| **IDH1 status, n (%)** |  |  |
| WT | 28 (80.0 %) | 28 (100%) |
| Mutant | 2 (5.7 %) | 0 |
| Not available | 5 (14.3 %) | 0 |
| **Tumor location, n (%)** |  |  |
| Frontal | 8 (22.9%) | 6 (21.4%) |
| Temporal | 5 (14.3%) | 4 (14.3%) |
| Parietal | 7 (20.0%) | 6 (21.4%) |
| Occipital | 1 (2.9%) | 1 (3.6%) |
| Multiregional | 11 (31.4%) | 8 (28.6%) |
| Deep-seated | 3 (8.6%) | 3 (10.7%) |
| **Tumor volume** |  |  |
| Median, cm<sup>3</sup> (range) | 14.00 (0.82–47.00) | 16.00 (0.84–47.00) |
| Available, n (%) | 26 (74.3%) | 23 (82.1%) |
| Not available, n (%) | 9 (25.7%) | 5 (17.9%) |

Abbreviations: IDH1, isocitrate dehydrogenase 1; MGMT, O6-methylguanine-DNA methyltransferase. Multiregional tumors were defined as unifocal tumors extending across more than one anatomic region. In the overall repeated-dose cohort, these included frontotemporal (n=2), frontoparietal (n=2), temporoparietal (n=4), parieto-occipital (n=2), and frontal-parahippocampal (n=1) locations; in the GBM cohort, these included frontoparietal (n=2), temporoparietal (n=3), parieto-occipital (n=2), and frontal-parahippocampal (n=1) locations. Deep-seated tumors included thalamic (n=2) and thalamic/basal ganglia (n=1) locations in both cohorts.

#### Treatment-Related Adverse Events

Of the repeated-dose patients, twenty-three experienced at least one Grade 1 AE (sixty-six events), fifteen experienced at least one Grade 2 AE (forty-one events), ten experienced at least one Grade 3 AE (twenty events), and one experienced at least one Grade 4 AE (two events) (Table 2). Overall, 27/35 patients (77.1%) experienced at least one AE, and 10/35 patients (28.6%) experienced at least one Grade ≥3 AE. No Grade 5 events were noted. Among Grade 1 and 2 AEs, fifty-seven (86.4%) Grade 1 and thirty-seven (90.2%) Grade 2 events were considered unrelated or unlikely related to the study intervention. Treatment-related AEs, defined as possibly or probably related to the study intervention, included nine Grade 1 events affecting five patients (14.3%) and two Grade 2 events affecting two patients (5.7%). All Grade 1 or 2 events required minimal or no intervention and subsequently resolved. Among Grade 3 and 4 AEs, twelve (60.0%) Grade 3 and one (50%) Grade 4 event were considered unrelated or unlikely related, while eight Grade 3 events affecting four patients (40.0%) and one Grade 4 event affecting one patient (50.0%) were considered possibly or probably related to the study intervention.

**Table 2.**
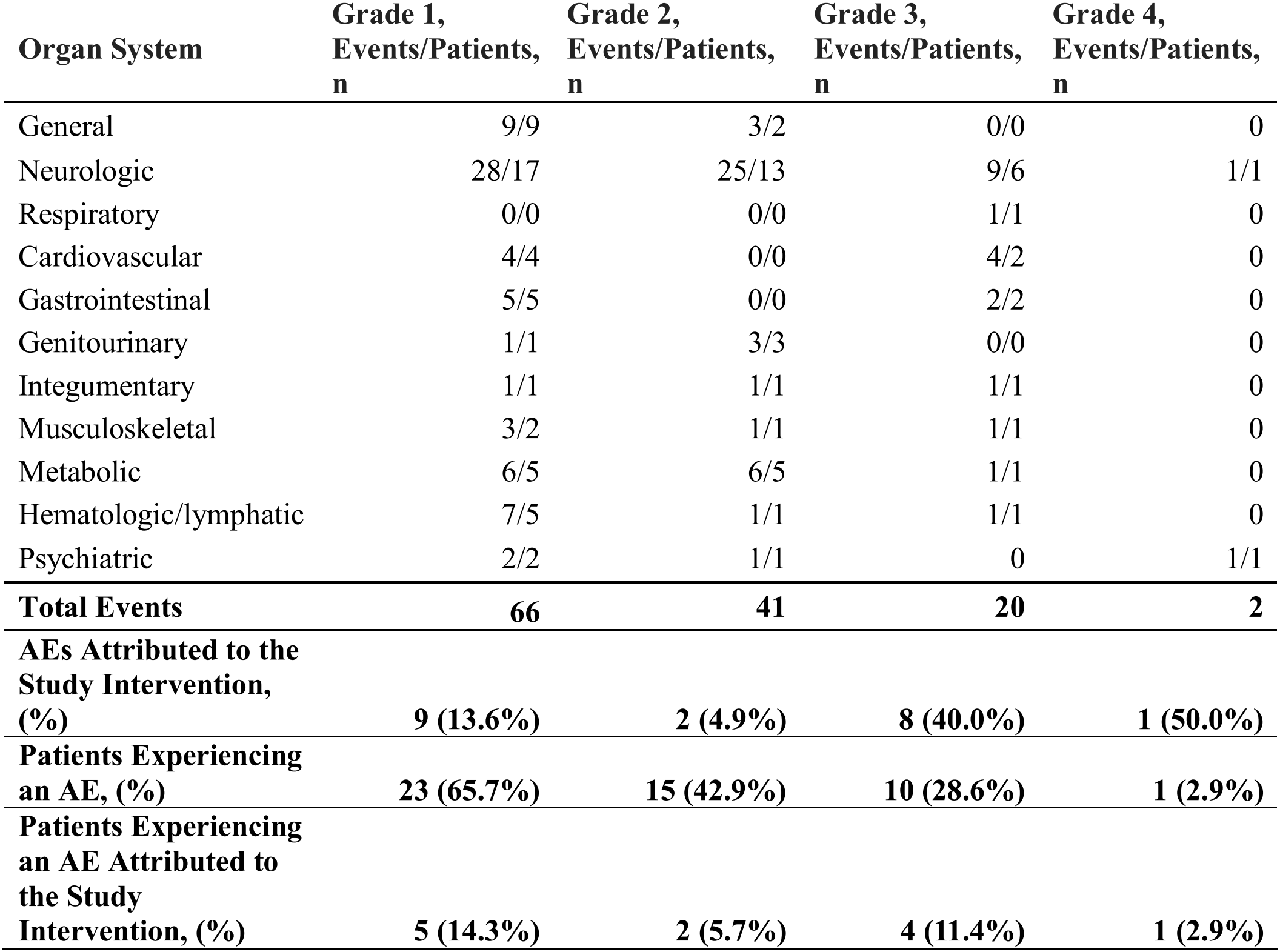
Distribution of adverse events by organ system and CTCAE grade among repeated-dose patients. Percentages for adverse events attributed to the study intervention are calculated using the total number of events within each CTCAE grade, whereas percentages of patients experiencing adverse events are calculated using the repeated-dose cohort (N = 35).

| **Organ System** | **Grade 1, Events/Patients, n** | **Grade 2, Events/Patients, n** | **Grade 3, Events/Patients, n** | **Grade 4, Events/Patients, n** |
|---|---|---|---|---|
| General | 9/9 | 3/2 | 0/0 | 0 |
| Neurologic | 28/17 | 25/13 | 9/6 | 1/1 |
| Respiratory | 0/0 | 0/0 | 1/1 | 0 |
| Cardiovascular | 4/4 | 0/0 | 4/2 | 0 |
| Gastrointestinal | 5/5 | 0/0 | 2/2 | 0 |
| Genitourinary | 1/1 | 3/3 | 0/0 | 0 |
| Integumentary | 1/1 | 1/1 | 1/1 | 0 |
| Musculoskeletal | 3/2 | 1/1 | 1/1 | 0 |
| Metabolic | 6/5 | 6/5 | 1/1 | 0 |
| Hematologic/lymphatic | 7/5 | 1/1 | 1/1 | 0 |
| Psychiatric | 2/2 | 1/1 | 0 | 1/1 |
| **Total Events** | **66** | **41** | **20** | **2** |
| **AEs Attributed to the Study Intervention, (%)** | **9 (13.6%)** | **2 (4.9%)** | **8 (40.0%)** | **1 (50.0%)** |
| **Patients Experiencing an AE, (%)** | **23 (65.7%)** | **15 (42.9%)** | **10 (28.6%)** | **1 (2.9%)** |
| **Patients Experiencing an AE Attributed to the Study Intervention, (%)** | **5 (14.3%)** | **2 (5.7%)** | **4 (11.4%)** | **1 (2.9%)** |

Of the eight Grade 3 AEs considered related to the study intervention, three were neurologic and included headache, nausea, and cerebral edema. The patient who developed headaches and nausea was evaluated in the emergency department, where CT imaging showed no evidence of intracranial hemorrhage. Symptoms resolved with standard medical management. The patient who developed cerebral edema was treated with corticosteroids to manage swelling. The remaining five Grade 3 events included three cardiovascular events (one pulmonary embolism and two deep venous thromboses), one integumentary event (skin infection), and one musculoskeletal event (neck pain). All related Grade 3 events resolved with standard medical treatment and monitoring.

The one Grade 4 neurologic AE, central cord syndrome, was considered related to the study intervention. The patient developed quadriplegia upon emergence from anesthesia following the second IA BV treatment. Brain MRI showed no evidence of stroke, whereas spinal MRI demonstrated findings concerning for an acute cord infarct in the setting of pre-existing mild multilevel degeneration. Although the exact etiology of the central cord syndrome is unclear, the patient had preexisting cervical spinal stenosis, and multidisciplinary evaluation favored a mechanical central cord syndrome over a vascular complication, with cervical spine hyperextension during endotracheal intubation considered a possible contributing mechanism.

#### Reasons for Trial Discontinuation

Of the seventeen single-dose patients, several did not proceed to a second IA BV treatment because of treatment-related contraindications, declining clinical status, or POD. Three patients developed conditions that precluded further BV therapy, including a CTCAE Grade 3 myocardial infarction approximately 1 month after IA BV, hydrocephalus requiring EVD placement approximately 3 months after treatment, and microperforated diverticulitis requiring hospitalization 1 month after treatment. Four additional patients were not retreated because of declining performance status or medical instability unrelated to the study intervention, including pneumonia with significant functional decline, a spinal fracture associated with reduced performance status, and progression accompanied by KPS decline to 50 or 60. Five additional patients demonstrated POD on follow-up imaging and were not recommended for repeat IA treatment because the treating team determined that further treatment was unlikely to provide meaningful clinical benefit. In four patients, tumor progression was observed beyond the initial recurrence site, presenting as multifocal disease or extensive infiltration to white matter tracts and deep brain structures, while one patient developed leptomeningeal disease. This progression patterns rendered highly localized treatment strategies, such as SIACI, unsuitable for comprehensive disease management.

Other patients did not continue with retreatment because of subsequent treatment decisions or death before the planned second procedure. One patient withdrew consent. One patient developed POD approximately 2.5 months after IA BV and elected to undergo re-resection and enroll in another clinical trial, while another developed POD after 2 months and elected hospice care. Two patients died before receiving a second IA BV treatment, including one who died suddenly approximately 3 weeks after mild POD was identified 3 months after the initial procedure and another who died from cardiopulmonary arrest after hospitalization for seizures approximately 1 month after IA BV.

Kaplan–Meier estimates of PFS and OS were calculated for patients who received a single dose. Median PFS was 2.8 months (95% CI, 1.9–4.0). The estimated PFS rates at 1, 2, 3, 4, and 5 months were 87.5% (95% CI, 58.6%–96.7%), 74.0% (95% CI, 44.6%–89.4%), 47.1% (95% CI, 21.6%–69.1%), 33.7% (95% CI, 12.3%–56.8%), and 6.7% (95% CI, 0.4%–26.2%), respectively. No patients remained progression-free at 6 months. Median OS was 6.4 months (95% CI, 2.8– 10.6). The estimated OS rates at 3, 6, and 9 months were 72.7% (95% CI, 36.3%–90.5%), 51.9% (95% CI, 19.6%–76.8%), and 38.9% (95% CI, 10.5%–67.4%), respectively, with no patients surviving to 12 months.

### Survival Analysis

Kaplan-Meier estimates of PFS and OS for the overall repeated-dose cohort receiving repeated dosing and confirmed GBM subgroup are summarized in Supplementary Table S1 and survival curves are shown in Figure 3. In the overall repeated-dose cohort, median PFS was 2.3 months (95% CI, 2.0–3.0), with estimated 1-, 2-, 3-, 4-, 5-, and 6-month PFS rates of 91.4% (95% CI, 75.7–97.2), 68.6% (50.5–81.2), 34.3% (19.3–49.8), 14.3% (5.2–27.7), 11.4% (3.6–24.2), and 8.6% (2.2–20.6), respectively. Median OS was 9.7 months (95% CI, 8.0–11.5), with estimated 6-, 12-, 18-, and 24-month OS rates of 88.3% (95% CI, 71.8–95.4), 32.4% (17.6–48.1), 11.8% (3.7–24.9), and 5.9% (1.1–17.2), respectively.

**Figure 3.**
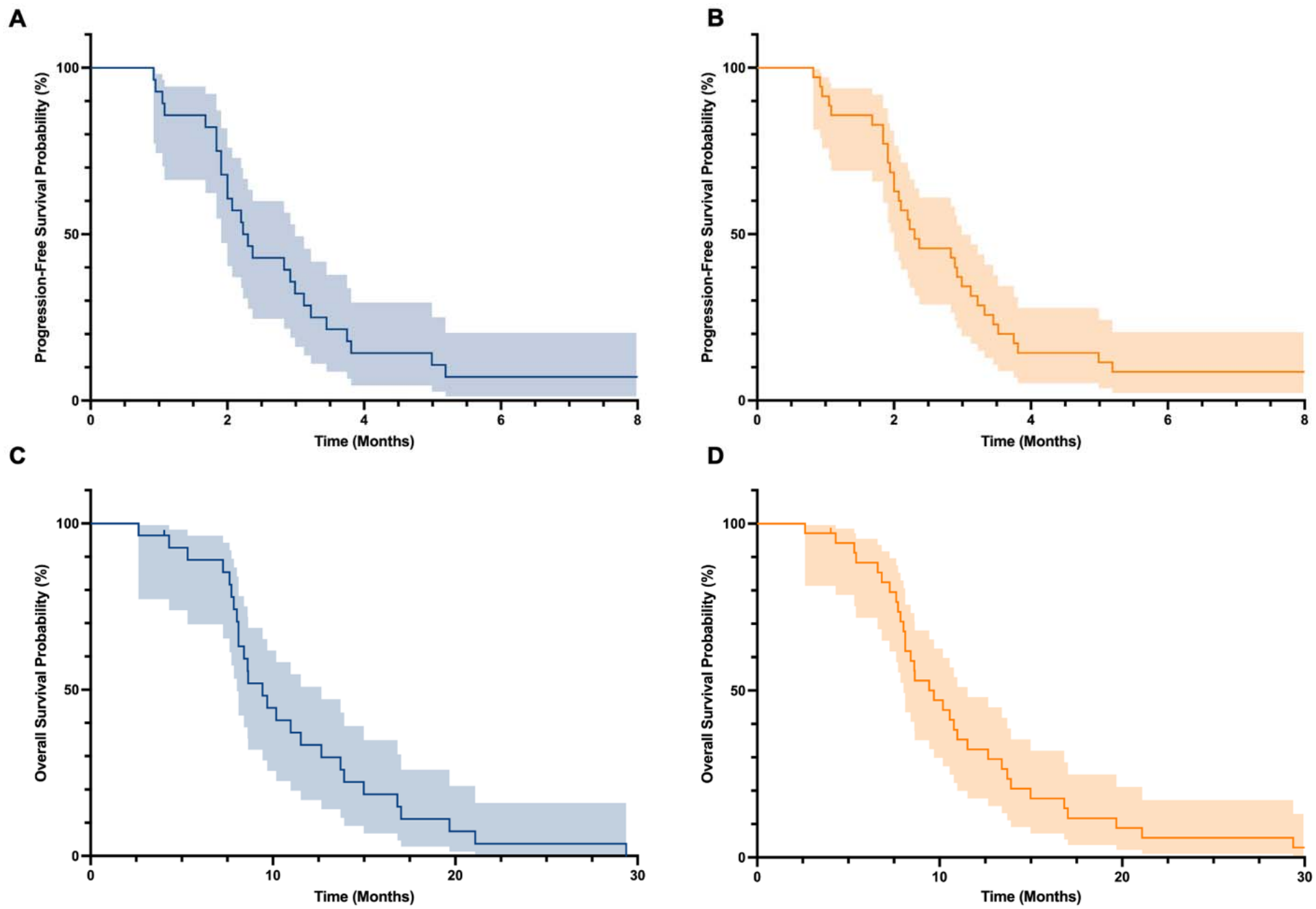
Kaplan-Meier Estimates of Progression-Free and Overall Survival in the Overall Repeated-Dose Cohort and Confirmed IDH-WT GBM Subgroup. **(A)** PFS in the overall repeated-dose cohort. **(B)** PFS in patients with confirmed IDH-WT GBM. **(C)** OS in the overall repeated-dose cohort. **(D)** OS in patients with confirmed IDH-WT GBM. Survival time was measured from the first IA BV administration; PFS was defined as time to radiographically confirmed progression of disease, and OS as time to death from any cause. Shaded regions represent 95% CIs. X-axis limits were applied to improve survival interpretability. Alt text: Four Kaplan–Meier survival plots arranged in a two-by-two grid. The upper panels show progression-free survival in the overall repeated-dose cohort and confirmed IDH-wildtype glioblastoma subgroup, while the lower panels show overall survival in the same groups. All survival curves decline over time, with shaded 95% confidence intervals and similar patterns between cohorts.

Survival estimates were similar in the confirmed IDH1-WT GBM subgroup, in which median PFS was 2.2 months (95% CI, 1.9–3.0), with estimated 1-, 2-, 3-, 4-, 5-, and 6-month PFS rates of 92.9% (95% CI, 74.3–98.2), 67.9% (47.3–81.8), 32.1% (16.1–49.3), 14.3% (4.5–29.5), 10.7% (2.7–25.1), and 7.1% (1.3–20.4), respectively. Median OS was 9.4 months (95% CI, 8.0–12.6), with estimated 6-, 12-, 18-, and 24-month OS rates of 89.0% (95% CI, 69.7–96.3), 33.4% (16.8–50.9), 11.1% (2.8–25.9), and 3.7% (0.3–15.9), respectively.

Among patients who underwent retreatment, the median time from the second IA BV treatment to subsequent POD was 2.0 months (95% CI, 1.8–2.6) in the overall repeated-dose cohort and 2.0 months (95% CI, 1.7–2.6) in the IDH1-WT GBM subgroup. The median time from the third IA BV treatment to POD was 1.0 month (95% CI, 0.8–2.1) and 1.0 month (95% CI, 0.7–2.2), respectively.

### Univariate and Multivariate Hazard Analysis

Univariate Cox proportional hazards regression was performed to evaluate associations between baseline characteristics with PFS and OS in the overall repeated-dose cohort and the confirmed IDH1-WT GBM subgroup (Supplementary Table S2). Across both cohorts, no significant associations with PFS or OS were observed for sex, MGMT status, dominant tumor laterality, extent of resection at the index surgical resection, tumor volume, recurrence setting at initiation of IA treatment, re-resection before IA treatment at recurrence, or extent of re-resection.

In the overall repeated-dose cohort, dominant tumor location was not significantly associated with PFS on the global test (p = 0.151). However, in category-specific comparisons using frontal tumors as the reference, parietal location was associated with a lower hazard of progression (HR 0.30; 95% CI, 0.11–0.83; p = 0.021). No significant location-based associations were observed for OS in the global test (p = 0.913) or category-specific comparisons. Increasing age was also associated with a higher hazard of progression (HR 1.03; 95% CI, 1.00–1.06; p = 0.041), corresponding to an approximately 3% increase in the hazard of progression per additional year of age, although age was not significantly associated with OS (p=0.613).

In the confirmed IDH1-WT GBM subgroup, dominant tumor location was significantly associated with PFS on global testing (p = 0.035). In category-specific comparisons, relative to frontal tumors, temporal (HR 0.12; 95% CI, 0.03–0.47; p = 0.002), parietal (HR 0.16; 95% CI, 0.05–0.56; p = 0.004), and occipital (HR 0.11; 95% CI, 0.02–0.67; p = 0.017) locations were each associated with a lower hazard of progression in category-specific comparisons. No significant location-based associations were observed for OS in the global test (p = 0.922) or category-specific comparisons. No other evaluated variable was significantly associated with PFS or OS.

Multivariable Cox proportional hazards models were performed using age, recurrence setting at initiation of IA treatment, and re-resection before first IA treatment as prespecified covariates. In the overall repeated-dose cohort, increasing age remained independently associated with a higher hazard of progression (adjusted HR 1.03; 95% CI: 1.00-1.07; p=0.043), corresponding again to an approximately 3% increase in the hazard of progression per additional year of age. Recurrence setting and re-resection before first IA treatment were not independently associated with PFS. No evaluated covariate was significantly associated with OS in the overall repeated-dose cohort. In the confirmed IDH1-WT GBM subgroup, none of the three covariates were significantly associated with either PFS or OS (Supplementary Table S3).

### Representative Case of Repeated SIACI of BV in Recurrent Glioblastoma

A man in their 50’s, with pathologically confirmed MGMT-methylated, IDH1-wild-type glioblastoma (CNS WHO grade 4) involving the left temporoparietal region was selected to illustrate the radiographic course following repeated IA BV treatment. At first recurrence, MRI demonstrated recurrent enhancing disease after standard chemoradiotherapy (Figure 4). Thirty days after the first IA BV treatment, MRI demonstrated a marked reduction in contrast enhancement. Radiographic progression was subsequently observed approximately 2 months after the first IA BV infusion, prompting a second treatment. The 30-day MRI following the second infusion again demonstrated regression of the enhancing lesion. A third recurrence was identified approximately 2 months after the second IA BV treatment, prompting a third and final IA BV infusion. In contrast to the responses observed after the first two treatments, the 30-day MRI following the third infusion demonstrated continued radiographic progression. This patient had a PFS and OS of 2.9 months and 8.6 months respectively. This case illustrates the transient radiographic responses that may occur following repeated IA BV administration, with diminishing disease control across successive recurrences.

**Figure 4.**
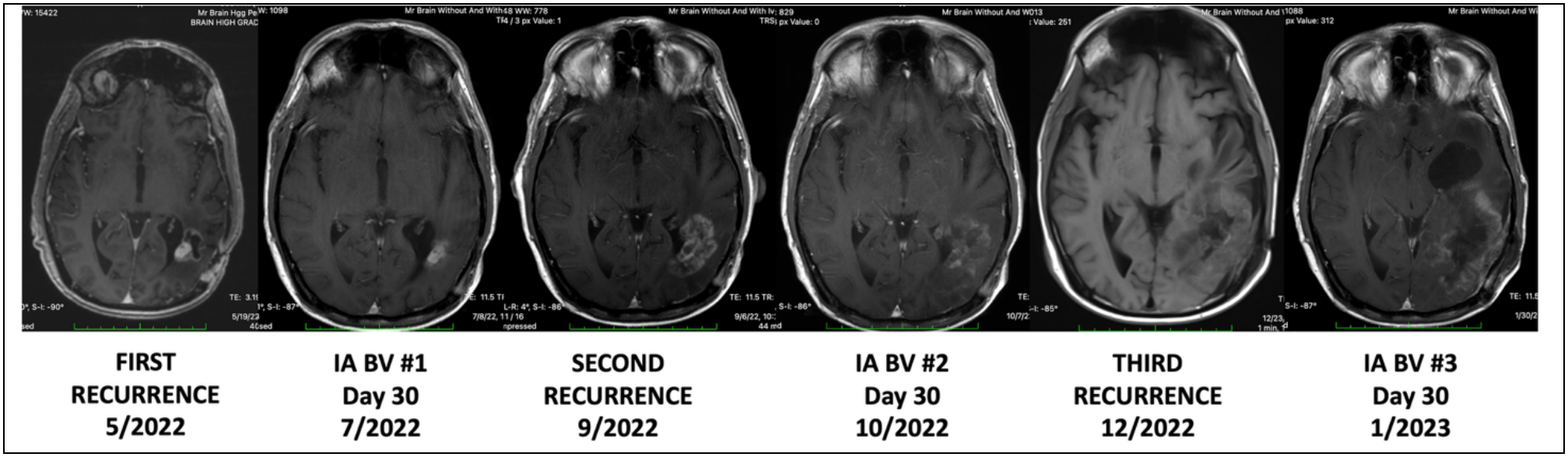
Representative radiographic response to repeated IA BV. Serial axial contrast-enhanced T1-weighted MR images demonstrate the radiographic course of a left temporoparietal GBM patient across three recurrences and repeated IA BV. At first recurrence, enhancing tumor is present in the left temporoparietal-occipital region, with marked reduction in contrast enhancement 30 days after the first IA BV treatment. Second recurrence demonstrates interval progression of enhancing disease, followed by renewed radiographic regression 30 days after the second IA BV treatment. Following the third recurrence, imaging 30 days after the third IA BV treatment demonstrates continued progression without the radiographic regression observed after the first two treatments. Alt text: Six axial brain MR images arranged chronologically, showing recurrent left temporoparietal glioblastoma before and after three intraarterial bevacizumab treatments. Tumor enhancement decreases following the first two treatments, with subsequent radiographic recurrence. Following the third treatment, persistent enhancing disease demonstrates continued progression without a comparable radiographic response.

## Discussion

In this prospective phase I/II study, repeated IA BV following BBBD was feasible and generally well tolerated in patients with localized rHGG. Survival outcomes were similar in the overall repeated-dose cohort (median PFS: 2.3 months; OS: 9.7 months) and confirmed IDH1-WT GBM subgroup (median PFS: 2.2 months; OS: 9.4 months). Importantly, these findings were observed in a previously treated population without protocol-imposed restrictions on tumor volume or extent of prior surgical resection. Tumor volumes reached 47 cm³, demonstrating the feasibility of repeated IA BV in patients with substantial tumor burden. These findings extend prior single-dose experience and support the feasibility of repeated regional BV administration following BBBD.^17^

Previous studies established the feasibility of SIACI BV following BBBD at doses up to 15 mg/kg, demonstrating radiographic reductions in tumor enhancement, volume, and perfusion without dose-limiting toxicity, and a median PFS of 3.9 months following a single 15 mg/kg infusion in recurrent GBM, with limited serious toxicity.^16, 17^ The present study extends this experience by evaluating repeated IA administration following subsequent episodes of disease progression. Although repeated administration was feasible and generally well tolerated, the relatively short progression-free intervals observed following retreatment highlight the need to further investigate whether repeated regional drug delivery can translate into sustained disease control.

The survival findings should be interpreted in the context of existing treatments for recurrent HGG, as BV has demonstrated radiographic activity and improved PFS without a consistent OS benefit. In the BRAIN study, BV monotherapy resulted in a median OS of approximately 9.2 months.^5^ Similarly, EORTC 26101 demonstrated that the addition of BV to lomustine prolonged median PFS compared with lomustine alone but did not improve OS, with a median OS of 9.1 months in the combination group.^8^ In the present study, median OS was 9.7 months in the repeated-dose cohort and 9.4 months in the confirmed GBM subgroup. These results fall within the range reported for BV-based therapy in rGBM and suggest that repeated IA administration can be performed without an apparent reduction in survival compared with established systemic approaches. Beyond clinical outcomes, IA BV may offer potential advantages over conventional IV administration. In a prior cost analysis, Burkhardt and colleagues estimated a 58.2% reduction in treatment-related costs with IA versus IV BV for rGBM.^22^ Although based on a small cohort and historical cost assumptions, these findings suggest potential cost savings with regional delivery and warrant prospective cost-effectiveness evaluation alongside clinical outcomes. Nevertheless, comparisons across studies should be made cautiously because of differences in patient selection, prior therapy, timing of treatment, and study design.

The observed PFS requires additional consideration because of the treatment strategy used in this trial. Because subsequent IA BV infusions were administered only after radiographically confirmed progression, PFS from the first treatment primarily reflects disease control following the initial infusion rather than the cumulative effect of repeated treatment. Among patients who underwent retreatment, the median time from the second IA BV treatment to subsequent POD was 2.0 months, while the median time from the third IA BV treatment to POD was 1.0 month. These relatively short post-retreatment intervals suggest that waiting for radiographic progression before administering subsequent IA BV may limit the opportunity to achieve sustained disease control. Future studies should therefore consider evaluating a predefined retreatment schedule, such as administration at fixed intervals, rather than reserving retreatment until POD. Such an approach could allow repeat IA BV to be delivered before substantial tumor progression or clinical decline, while also providing a more standardized framework for assessing the cumulative effect of repeated treatment. However, more frequent IA administration would increase procedural risks and potentially diminish its practical advantages over IV BV, which is commonly administered every two weeks.

Safety remains a key consideration for repeated IA therapy given the systemic risks of VEGF inhibition and procedural risks associated with angiography, catheterization, BBBD, and anesthesia.^23^ In the present cohort, most adverse events were low grade, and the majority were considered unrelated or unlikely related to study treatment. Notably, relatively few patients experienced AEs attributable to the study intervention, including five (14.3%) with Grade 1, two (5.7%) with Grade 2, four (11.4%) with Grade 3, and one patient (2.9%) with Grade 4 AEs. No Grade 5 treatment-related toxicity occurred. Among treatment-related Grade 3 events, neurologic, cardiovascular, integumentary, and musculoskeletal complications were observed and were managed with standard medical treatment. One Grade 4 neurologic event involving central cord syndrome occurred following the second IA BV procedure. Multidisciplinary evaluation favored a mechanical injury associated with pre-existing cervical stenosis and possible neck hyperextension during intubation rather than a direct cerebrovascular complication of IA infusion. Although causality remains uncertain, this event highlights the importance of considering cervical spine pathology, procedural positioning, and anesthesia-related risks when selecting patients for repeated endovascular treatment. Advances in neuroendovascular catheter technology and procedural techniques may further improve the safety and accessibility of repeated IA BV administration. Previous studies have demonstrated the feasibility of administering intra-arterial chemotherapy under conscious sedation rather than general anesthesia.^15^ Accordingly, future investigations should evaluate whether repeated SIACI BV following BBBD can be safely performed under conscious sedation or monitored anesthesia care in appropriately selected patients, potentially reducing anesthesia-related risks and procedural resource utilization. Additionally, the safety profile observed in our cohort should be interpreted in the context of established systemic BV therapies. The BRAIN study reported Grade 3 or higher adverse events in nearly half of patients receiving BV monotherapy, while EORTC 26101 reported Grade 3–5 events in 63.6% of patients receiving BV with lomustine.^5, 8^ Direct comparison of toxicity rates between these studies is limited by differences in treatment duration, concomitant therapy, attribution, and adverse-event reporting. Consequently, controlled studies are needed to determine whether repeated IA BV offers a more favorable safety profile than systemic administration.

Exploratory Cox analyses identified associations between age, tumor location, and PFS, but not OS. In the overall repeated-dose cohort, increasing age was associated with a higher hazard of progression, while parietal tumors had a lower progression hazard than frontal tumors. In the IDH1-WT GBM subgroup, temporal, parietal, and occipital locations were associated with lower progression hazards relative to frontal tumors. Age remained independently associated with PFS in multivariable analysis, while recurrence setting and re-resection were not significantly associated with survival outcomes. Notably, neither tumor volume nor extent of resection was associated with PFS or OS. Together with the absence of tumor-size restrictions in the study protocol, these findings suggest that repeated IA BV may be a potential treatment option for patients with varying tumor burdens and degrees of surgical resection. Given the small sample size, limited representation of certain tumor locations, and incomplete molecular characterization, these associations are hypothesis-generating rather than evidence of treatment-specific predictive biomarkers. Additionally, assigning a single dominant location to multiregional tumors may introduce misclassification, while observed PFS differences may reflect variations in tumor biology, molecular characteristics, eloquent structure involvement, surgical accessibility, and spread patterns rather than an independent effect of tumor location.^24^ Larger cohorts incorporating more comprehensive profiling will be required to determine whether specific biologic or anatomic subgroups derive differential benefit from IA BV.

Several limitations should be considered when interpreting these findings. First, this was a single-arm, non-randomized study without a control group, preventing determination of whether repeated IA BV improves survival relative to IV BV or other salvage therapies. Second, the sample size was small and this limited molecular subgroup analyses. Additionally, evolving diagnostic criteria and inconsistent MGMT promoter methylation testing over the approximately 15-year enrollment period contributed to incomplete molecular characterization. The extended enrollment period also spanned a major change in the classification of GBM. Under the 2021 WHO framework, the diagnosis of GBM is reserved for IDH-wildtype tumors, while IDH-mutant grade 4 tumors are classified as astrocytoma, IDH-mutant rather than glioblastoma.^25^ Accordingly, a separate analysis was performed in the 28 patients meeting current criteria for GBM IDH-WT, CNS WHO grade 4, with results similar to those observed in the overall repeated-dose cohort.

An additional limitation is the requirement that patients receive at least two IA BV treatments to be considered part of the repeated-dose cohort. Because repeat treatment was administered only after progression, patients had to remain alive and clinically eligible for another procedure to enter the final analysis. Among the 17 patients excluded after receiving only one IA BV treatment, three developed medical conditions that precluded further treatment, four experienced declining performance status or medical instability, and five demonstrated radiographic progression but were not recommended for retreatment because the treating team determined that further IA BV was unlikely to provide meaningful clinical benefit. The remaining five patients did not undergo retreatment because of withdrawal of consent (n=1), pursuit of alternative treatment (n=1), transition to hospice care (n=1), or death before a second procedure (n=2). These findings highlight that the inability to undergo repeated treatment was frequently due to clinical deterioration that precluded further intervention or physician assessment that additional treatment was unlikely to provide meaningful clinical benefit. Therefore, excluding these patients may introduce selection and survivorship bias, as survival estimates from the repeated-dose cohort may preferentially reflect outcomes among patients with sufficient performance status and survival to undergo retreatment rather than all patients initiating IA BV. Although this design is appropriate for assessing the feasibility of repeated dosing, future trials should prospectively include all patients receiving at least one IA BV treatment in a full analysis set, with repeated-treatment exposure evaluated separately. Also, the distribution of the total BV dose across one or more arterial territories may influence regional drug delivery and warrants further investigation in future studies.

Despite these limitations, this study demonstrates the feasibility and acceptable safety profile of repeated SIACI BV following BBBD in patients with localized HGG, with survival outcomes comparable to those reported for established BV-based therapies, while the regional delivery approach provides a potential method to increase local drug exposure without requiring frequent systemic administration. However, absence of a control arm prevents conclusions regarding superiority. Given the manageable toxicity profile observed in this study, future investigations should incorporate quality-of-life assessments to determine whether repeated IA BV can preserve patient-reported quality of life while providing disease control. A larger prospective randomized study comparing repeated IA BV with standard systemic IV therapy, incorporating contemporary molecular classification, standardized assessment of quality of life, and survival endpoints following each treatment, is warranted to determine whether this approach offers a clinically meaningful advantage for patients with recurrent HGG.

## Conclusion

Our study suggests that repeated dosing of BV following BBBD is feasible and has an acceptable safety profile in patients with rHGG, based on the limited observed treatment-related AEs. Survival outcomes were comparable to those reported with existing BV-based approaches in recurrent disease, supporting the potential of repeated SIACI BV delivery. Larger prospective controlled studies are warranted to determine whether this approach provides a clinical benefit over standard systemic IV BV therapy.

## Ethics

This prospective phase I/II clinical trial (NCT01269853) was approved by the Weill Cornell Medical College Institutional Review Board and the Northwell Health Institutional Review Board and was conducted under U.S. Food and Drug Administration Investigational New Drug application 107402. Written informed consent was obtained from all participants before enrollment and initiation of study procedures.

## Authorship

Conceptualization: J.B., T.W., Y.S., D.L.; Methodology: J.B., T.W., Y.S., D.L., S.M.M., E.K.; Investigation: S.M.M., E.K., T.W., S.B., F.S., J.A., S.Ma., O.V., S.A.M., Y.S., D.L., J.B.; Data curation: S.M.M., E.K., F.S.; Formal analysis: S.M.M., E.K.; Visualization: S.M.M., E.K.; Writing – original draft: S.M.M., E.K., S.B.; Writing – review and editing: S.M.M., E.K., T.W., S.B., F.S., J.A., S.Ma., O.V., S.A.M., Y.S., D.L., J.B.; Supervision: J.B., T.W.; Project administration: T.W., S.M.M., F.S.; Resources: J.B., T.W., Y.S., D.L.; Validation: S.M.M., T.W., J.B. All authors reviewed and approved the final manuscript and agree to be accountable for the work.

## Data Availability

All data was readily available within the sponsoring institutions records as this was a prospectively designed study. The deidentified data supporting the findings of this study may be made available from the corresponding author upon reasonable request, subject to institutional approval and applicable ethical and privacy restrictions.

