## Supplemental Tables 1-3 for "Repeated Superselective Intraarterial Bevacizumab Following Blood Brain Barrier Disruption for Recurrent Unifocal High-Grade Glioma: A Phase I/II Trial"

**Supplementary Table S1. Kaplan-Meier Estimates of PFS and OS in the Overall Cohort and Confirmed IDH1-WT GBM Subgroup.** Median PFS and OS are reported in months with corresponding 95% confidence intervals (CIs). PFS estimates at prespecified time points represent the estimated percentage of patients remaining progression-free, whereas OS estimates represent the estimated percentage of patients surviving at each time point.

| Survival outcome | Overall cohort (N = 35), Estimate (95% CI) | IDH1-WT GBM cohort (N = 28), Estimate (95% CI) |
| --- | --- | --- |
| **PFS** | | |
| Median PFS, months | 2.3 (2.0-3.0) | 2.2 (1.9-3.0) |
| 1-month PFS, % | 91.4 (75.7-97.2) | 92.9 (74.3-98.2) |
| 2-month PFS, % | 68.6 (50.5-81.2) | 67.9 (47.3-81.8) |
| 3-month PFS, % | 34.3 (19.3-49.8) | 32.1 (16.1-49.3) |
| 4-month PFS, % | 14.3 (5.2-27.7) | 14.3 (4.5-29.5) |
| 5-month PFS, % | 11.4 (3.6-24.2) | 10.7 (2.7-25.1) |
| 6-month PFS, % | 8.6 (2.2-20.6) | 7.1 (1.3-20.4) |
| **OS** | | |
| Median OS, months | 9.7 (8.0-11.5) | 9.4 (8.0-12.6) |
| 6-month OS, % | 88.3 (71.8-95.4) | 89.0 (69.7-96.3) |
| 12-month OS, % | 32.4 (17.6-48.1) | 33.4 (16.8-50.9) |
| 18-month OS, % | 11.8 (3.7-24.9) | 11.1 (2.8-25.9) |
| 24-month OS, % | 5.9 (1.1-17.2) | 3.7 (0.3-15.9) |
| Median time from IA2 to POD (months) | 2.0 (1.8-2.6) | 2.0 (1.7-2.6) |
| Median time from IA3 to POD (months) | 1.0 (0.8-2.1) | 1.0 (0.7-2.2) |

**Supplementary Table S2**. **Univariate Cox Proportional Hazards Analysis of PFS and OS in the Overall Cohort and IDH1-WT GBM Subgroup.** Sample size varied across analyses according to covariate availability. Patients with missing data for a given covariate were excluded from the corresponding univariate model. For tumors spanning multiple anatomic regions, a neuroradiologist reviewed the imaging to determine the dominant tumor location used for categorical classification. Statistically significant associations, defined as $p < 0.05$, are shown in bold and with a * symbol.

| Variable | All Patients | | GBM IDH WT Patients | |
| --- | --- | --- | --- | --- |
| | **PFS** | **OS** | **PFS** | **OS** |

| | n | HR (95% CI) | p-value | HR (95% CI) | p-value | n | HR (95% CI) | p-value | HR (95% CI) | p-value |
|---|---|---|---|---|---|---|---|---|---|---|
| Age | 35 | **1.03 (1.00-1.06)** | **0.041*** | 1.01 (0.98-1.03) | 0.613 | 28 | 1.02 (0.99-1.06) | 0.240 | 0.99 (0.97-1.02) | 0.624 |
| Sex (female vs. male) | 35 | 1.02 (0.50-2.80) | 0.963 | 1.15 (0.57-2.35) | 0.697 | 28 | 0.80 (0.37-1.75) | 0.582 | 0.94 (0.42-2.08) | 0.875 |
| MGMT Status (methylated vs. unmethylated) | 25 | 0.93 (0.40-2.13) | 0.859 | 0.59 (0.24-1.44) | 0.243 | 22 | 0.95 (0.38-2.36) | 0.907 | 0.50 (0.18-1.40) | 0.189 |
| Dominant Tumor Laterality (left vs. right) | 35 | 1.41 (0.70-2.83) | 0.331 | 1.22 (0.61-2.45) | 0.572 | 28 | 1.11 (0.52-2.38) | 0.791 | 0.89 (0.41-1.95) | 0.774 |
| Tumor volume | 26 | 1.01 (0.98-1.05) | 0.446 | 0.99 (0.96-1.03) | 0.692 | 23 | 1.01 (0.97-1.05) | 0.643 | 0.99 (0.95-1.03) | 0.535 |
| **Dominant Tumor Location** | 35 | | 0.151 | | 0.913 | 28 | | **0.035*** | | 0.922 |
| Temporal vs. Frontal | 8 | 0.37 (0.13–1.07) | 0.066 | 1.06 (0.38–2.99) | 0.912 | 6 | **0.12 (0.03–0.47)** | **0.002*** | 0.77 (0.22–2.73) | 0.691 |
| Parietal vs. Frontal | 11 | **0.30 (0.11–0.83)** | **0.021*** | 0.80 (0.30–2.13) | 0.649 | 10 | **0.16 (0.05–0.56)** | **0.004*** | 1.15 (0.38–3.51) | 0.803 |
| Occipital vs. Frontal | 3 | 0.27 (0.07–1.09) | 0.067 | 1.15 (0.29–4.55) | 0.843 | 2 | **0.11 (0.02–0.67)** | **0.017*** | 1.60 (0.29–8.87) | 0.594 |
| Deep seated vs. Frontal | 5 | 0.74 (0.24–2.28) | 0.602 | 1.33 (0.42–4.27) | 0.629 | 4 | 0.29 (0.07–1.21) | 0.089 | 1.21 (0.31–4.74) | 0.779 |
| **EOR for Index Resection** | 30 | | 0.515 | | 0.471 | 25 | | 0.458 | | 0.362 |
| STR vs. GTR | 10 | 0.62 (0.27-1.44) | 0.268 | 0.61 (0.26-1.44) | 0.260 | 8 | 0.55 (0.21-1.42) | 0.215 | 0.51 (0.19-1.37) | 0.183 |
| Biopsy vs. GTR | 2 | 1.10 (0.25-4.82) | 0.902 | 1.25 (0.28-5.51) | 0.771 | 2 | 0.95 (0.21-4.23) | 0.948 | 1.22 (0.27-5.52) | 0.794 |
| First IA after 1st or 2nd Recurrence (2nd vs. 1st) | 35 | 1.23 (0.61-2.47) | 0.567 | 1.30 (0.64-2.67) | 0.473 | 28 | 1.14 (0.54-2.44) | 0.731 | 1.23 (0.56-2.72) | 0.601 |

| | | | | | | | | | | |
|---|---|---|---|---|---|---|---|---|---|---|
| Re-resection before first IA (yes vs. no) | 35 | 0.92 (0.39-2.14) | 0.842 | 0.64 (0.27-1.53) | 0.318 | 28 | 0.97 (0.40-2.32) | 0.938 | 0.60 (0.24-1.51) | 0.279 |
| EOR at re-resection (STR vs. GTR) | 20 | 1.26 (0.49-3.22) | 0.631 | 1.11 (0.41-2.99) | 0.834 | 19 | 0.95 (0.35-2.55) | 0.914 | 1.42 (0.50-4.05) | 0.517 |

**Supplementary Table S3. Multivariable Cox Proportional Hazards Analysis of PFS and OS.** Statistically significant associations, defined as $p < 0.05$, are shown in bold and with a * symbol.

| | PFS | | OS | |
|---|---|---|---|---|
| **Variable** | **HR (95% CI)** | **p-value** | **HR (95% CI)** | **p-value** |
| **All Patients (n=35)** | | | | |
| Age | **1.03 (1.00-1.07)** | **0.043*** | 1.01 (0.98-1.03) | 0.575 |
| First IA after 1st or 2nd Recurrence (2nd vs. 1st) | 1.07 (0.52-2.21) | 0.862 | 1.31 (0.63-2.69) | 0.470 |
| Re-resection before first IA (yes vs. no) | 0.74 (0.30-1.86) | 0.523 | 0.64 (0.27-1.53) | 0.313 |
| **GBM Cohort (n=28)** | | | | |
| Age | 1.02 (0.99-1.06) | 0.221 | 1.00 (0.97-1.03) | 0.802 |
| First IA after 1st or 2nd Recurrence (2nd vs. 1st) | 1.12 (0.52-2.41) | 0.770 | 1.23 (0.54-2.81) | 0.620 |
| Re-resection before first IA (yes vs. no) | 0.79 (0.30-2.10) | 0.639 | 0.60 (0.24-1.52) | 0.280 |
